# Monitoring Bundibugyo Ebolavirus disease and experimental therapy using whole-blood proteomics

**DOI:** 10.64898/2026.12.14.26369932

**Authors:** Luise C. Nagel, Pinkus Tober-Lau, Torsten Schwecke, Daniela Ludwig, Kathrin Textoris-Taube, Lara Bardtke, Josua Sellmaier, Stefanie Jentzsch, Alexander Uhrig, Frieder Pfäfflin, Miriam S. Stegemann, Tilman Lingscheid, Katrin M. Heim, Han Ngoc Le, Christian Gaebler, Andre Fischer, Paulina Tarnow, Matthias Zehner, Henning Gruell, Florian Klein, Till D. Best, Victor M. Corman, Christian Drosten, Michael Mülleder, Charité Ebola Taskforce, Leif Erik Sander, Florian Kurth, Markus Ralser

**Author notes:** To whom correspondence should be addressed: Correspondence: Prof. Florian Kurth MD Department of Infectious Diseases and Critical Care Medicine Charité – University Medical Center Berlin, Augustenburger Platz 1, 13353 Berlin, Germany. These authors contributed equally to the work (Luise C. Nagel, Pinkus Tober-Lau, Torsten Schwecke, Florian Kurth, Markus Ralser).

## Abstract

We report on a patient with Bundibugyo ebolavirus (BDBV) disease and a family member with high-risk exposure. The patient received an investigational monoclonal antibody combination, MBP134, while the family contact received MBP134 as post-exposure prophylaxis. To address the diagnostic gaps in the management of BDBV infection and MBP134 treatment, we conducted longitudinal disease monitoring from admission until discharge over 21 days using low-volume whole-blood untargeted proteomics. We report the simultaneous quantification of BDBV viral proteins, characterization of the systemic host response, and specific monitoring of the administered monoclonal antibodies, distinguished from endogenous immunoglobulins. BDBV proteins declined simultaneously with phenotypic recovery. MBP134 abundance and GP-reactive IgG followed closely matching trajectories in the contact, GP-reactive IgG continued to rise until day 3 in the patient, despite declining MBP134 levels, indicating an ongoing endogenous antibody response. Host proteome changes captured the resolution of systemic inflammation, coagulation abnormalities, and vascular perturbations during recovery. Whole blood proteomics thus bears the potential for simultaneously tracking pathogen burden, therapeutic antibody kinetics, and host response, without the need for analyte-specific reagents.

## Introduction

Bundibugyo ebolavirus (BDBV), a member of the genus *Orthoebolavirus* in the family *Filoviridae*, causes a severe and potentially fatal viral hemorrhagic fever in humans ^1,2^. Only two previous outbreaks caused by BDBV have been documented, in Uganda in 2007, and in the Democratic Republic of the Congo (DRC) in 2012, with a total of 206 cases ^3^. Reported case-fatality rates (CFR) were approximately 40–56%. With over 10,000 cases, over 5,000 deaths, and an estimated CFR of 49%, the current outbreak in the DRC is the second largest outbreak of *Orthoebolavirus* infections, after the Zaire ebolavirus (EBOV) outbreak in West Africa in 2013-2016 ^4^. Transmission occurs primarily through direct contact with infected bodily fluids or contaminated materials. Following an incubation period of 2 to 21 days, BDBV infection typically presents with fever, fatigue, myalgia, vomiting, and diarrhea, potentially progressing to multiorgan dysfunction and hemorrhagic manifestations. Although supportive care can improve survival, no BDBV-specific vaccines or therapeutics are currently licensed, highlighting the need for improved diagnostics, effective countermeasures, and a better understanding of BDBV pathogenesis ^1–3^.

Infections with emerging pathogens, such as BDBV, pose a particular challenge for clinical and laboratory monitoring, as pathogen-specific diagnostic and treatment-monitoring assays may be unavailable and their development and validation can take considerable time. However, time to develop specific tools is constrained in situations that require rapid and emergency responses. The situation is particularly challenging in case of Risk Group 4 (RG-4) pathogen infections, which demand significant biosafety precautions in sample logistics, often limiting laboratory monitoring to simple point-of-care testing instead of broad monitoring of emergency interventions needed in such cases ^5,6^. Additional regulatory and practical challenges emerge when such a disease is managed for the first time on a different continent.

By facilitating the untargeted quantification of proteins across species, without the need for specific antibodies, oligonucleotides or other customly synthesized reagents, mass spectrometry based proteomics offer a complementing strategy to monitor systemic host responses to emerging pathogens ^7–9^. Indeed, independence from specific reagents and reduced sample volume requirements constitute a significant advantage in situations that require a rapid response. Since the COVID-19 pandemic, which first demonstrated the broad potential of disease characterization by mass spectrometry-based untargeted proteomics^8,10,11^, the methodology has been developed further and now reaches a higher level of sensitivity and dynamic range. Notably, next to plasma and serum, proteomics is increasingly applicable to whole blood samples, including dried blood sample preparations^12^, which could fundamentally enhance its applicability in many endemic regions with limited capabilities for sample processing or maintaining cold chains, and for infections with RG-4 pathogens, where sample handling is particularly challenging due to safety regulations. The value of untargeted, whole blood proteomics has thus far not been investigated for clinical monitoring of disease and medical interventions under challenging biosafety level 4, real-world scenarios. Besides pathogen detection, proteomics can be used to distinguish monoclonal antibodies from endogenous immunoglobulins and to monitor their *in vivo* kinetics. This capability was exploited during the COVID-19 pandemic, when targeted mass spectrometry enabled therapeutic antibody monitoring in the absence of dedicated immunoassays^13,14^. However, this approach has not been demonstrated using untargeted whole-blood proteomics in an individual treatment case so far.

Here, we describe a case of BDBV emergency treatment, in which untargeted, whole blood proteomics was investigated to quantify BDBV viral proteins, monitor treatment with an investigational monoclonal antibody combination, and capture the host response during the clinical course of Bundibugyo virus disease (BVD). Building on established collaboration between clinicians, biochemists, and bioinformatic scientists with deep domain expertise, we were able to adapt our analytics and monitoring strategy to BDBV, a RG-4 viral pathogen, within hours upon receiving an emergency request, highlighting the critical relevance of interdisciplinary teams to mount rapid response strategies. We report the simultaneous quantification of BDBV viral proteins in whole blood without specific enrichment or pathogen-specific reagents, the quantification of externally administered investigational monoclonal antibodies (mABs), and time-resolved measurement of the host proteome response from minimal volumes of whole-blood samples. Our case study thus demonstrates the rising potential of whole-blood proteomics in closing diagnostic gaps, particularly in situations that demand rapid response, and to provide missing, deep molecular data in characterizing disease and therapy responses.

## Results

### Case description

Early in the ongoing 2026 BDBV outbreak emerging from Ituri province, DRC, an otherwise healthy male healthcare worker in his 30s acquired BDBV infection, confirmed by RT-PCR, and was medically evacuated to our high-level isolation unit (HLIU) in Berlin, Germany ^15^. Initial symptoms comprised malaise, myalgia, and asthenia, followed by fever, vomiting, diarrhea, and transient cognitive impairment (**Figure 1a**) ^15^.

**Figure 1:**
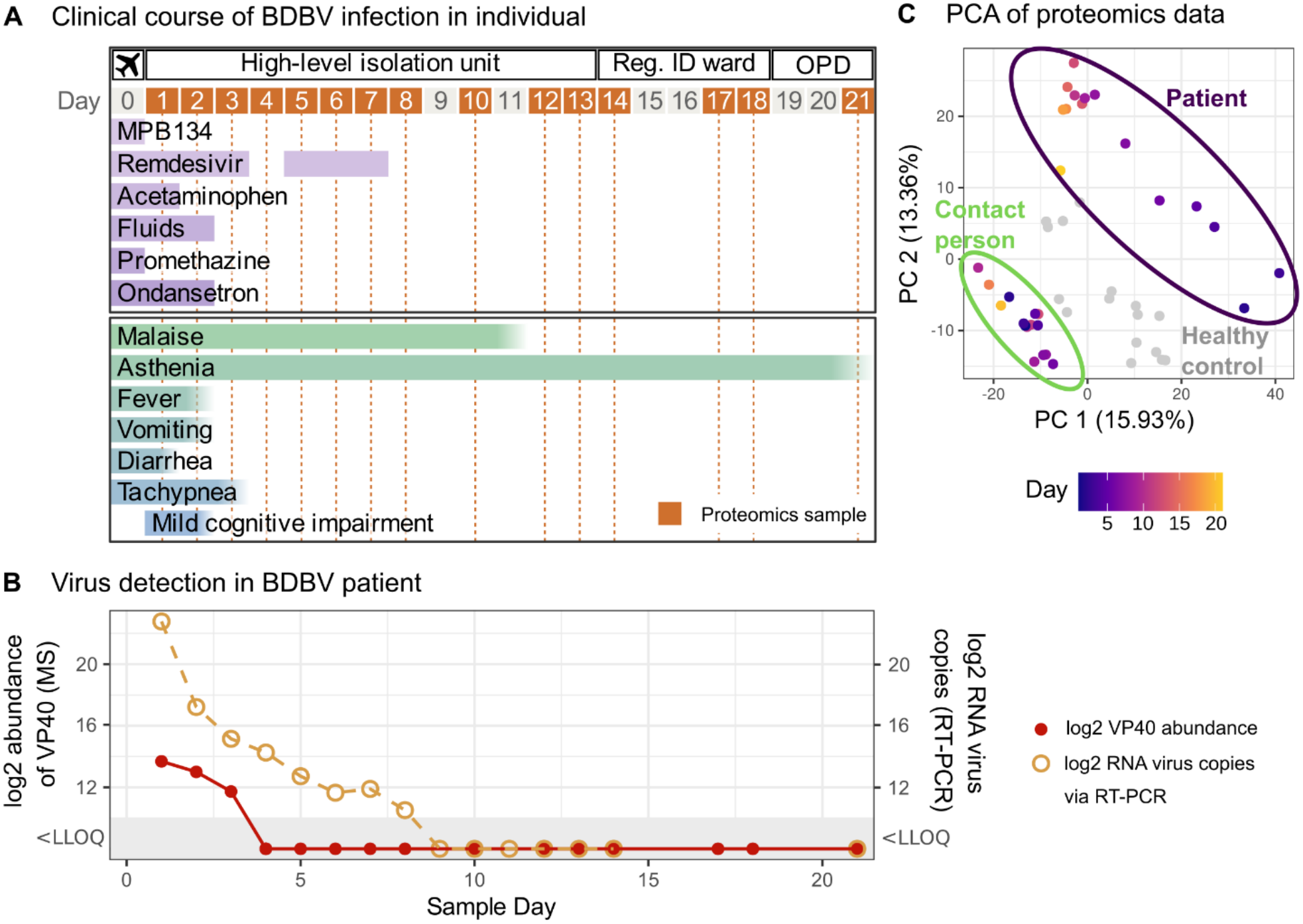
Proteomics quantification of BDBV VP40 protein in whole blood samples. **a)** Treatment and clinical time course of the individual with BDBV infection. Day 0 marks the day of treatment initiation during air-bound medical evacuation, three days after symptom onset. Days for which proteomic data has been generated are marked orange. **b)** Log2 abundance of the BDBV matrix protein VP40 detected in LC-MS data from whole blood samples (red) and viral RNA virus copies quantified by RT-PCR (orange) in patient plasma over time. **c)** The whole blood proteome of the patient, contact person & healthy control samples, shown as a Principal Component Analysis (PCA). Patient and contact person samples are color-coded according to the day of sampling. Controls (healthy volunteers) are depicted in grey. OPD outpatient department.

The patient had received a single dose of rVSV-ZEBOV vaccine approximately 40 months earlier. During air-bound medical evacuation, three days after symptom onset and two days after initial diagnosis, the patient received 50 mg/kg of the investigational pan-ebolavirus monoclonal antibody combination MBP134, consisting of the two broadly neutralizing antibodies ADI-23774 and ADI-15878 ^16^, under an FDA Emergency Investigational New Drug (eIND) authorization, in combination with remdesivir (day 0; **Figure 1a**). At admission to our HLIU (day 1), the patient was febrile and markedly asthenic and had thrombocytopenia, lymphopenia, elevated aminotransferases and an increased C-reactive protein (CRP). From day 3 after starting antiviral treatment with a single dose of MBP134 and daily doses of remdesivir, marked clinical improvement was observed, accompanied by normalization of platelet and lymphocyte counts and declining inflammatory markers. Viral RNA concentrations decreased progressively from day 1 after start of treatment and were below the RT-PCR detection limit in plasma by day 9 (**Figure 1b**). The patient was discharged in improved clinical condition on day 18 after admission, three weeks after the initial positive BDBV PCR test (**Figure 1a**). The patient’s spouse reported occupational exposure to the same index patient in addition to high-risk household contact with the patient. Following an interdisciplinary discussion, the contact person (CP) was offered postexposure prophylaxis and received MPB134 (50mg/kg bodyweight). The CP remained clinically well and without RT-PCR evidence of viral infection throughout follow-up. Details on the clinical course, laboratory findings and treatment response of the patient and CP have been published separately ^15,17^.

### Monitoring BDBV infection by whole-blood proteomics

In order to monitor viral proteins, hallmarks of viral disease, and the administered antibodies by proteomics, whole-blood samples of the patient and the CP were collected longitudinally during routine clinical blood draws (**Figure 1a**). Peptides were generated from inactivated whole-blood samples through tryptic digestion (see **Methods**) and analyzed by LC-MS/MS on an Orbitrap Astral Zoom mass spectrometer in narrow window data-independent acquisition (DIA) mode. The obtained proteomic raw data was analyzed via DIA-NN^18^ using a spectral library generated to cover the human proteome from information stored in UniProt ^19^, expanded by the amino acid sequence of the BDBV proteins derived from the patient-specific viral genome sequence (pathoplexus.org, accession number PP_006XXY5.1), as well as by amino acid sequences of the investigational neutralizing antibody cocktail MBP134 ^16,20^.

In total, 1,467 proteins were consistently quantified across all samples. PCA visualization of the data showed a strong group dependent effect, which separated the patient, CP, and healthy control samples (**Extended Data Figure 1a**). Furthermore, the proteome data revealed a time course-dependent signal in the patient (**Figure 1c**). This time course-dependent signal was not present in the CP, and therefore likely reflects the clinical course and recovery from BVD.

### Direct BDBV protein detection by untargeted proteomics in whole blood

Although attempts to isolate a replication-competent virus remained unsuccessful^15^, BDBV RNA was detectable by RT-PCR in plasma until sample day 8 (**Figure 1b**)^15^. We thus attempted a direct quantification of viral proteins using DIA proteomics by including BDBV protein sequences in the spectral library used for DIA-NN searches (see **Methods**). In proteomes generated from samples collected on days 1-3, we detected several peptides matching the BDBV viral matrix protein VP40. These signals were exclusively identified in patient samples, but in neither CP nor control samples. The BDBV specific peptides had highest levels at the day of admission and decreased steadily over the first three days after initiation of antiviral treatment, after which the levels dropped below detection limit (**Figure 1b**), coinciding with clinical improvement.

### Longitudinal sequence-specific quantification of investigational antibodies

Serological analyses in the patient and CP demonstrated high levels of glycoprotein (GP)-reactive IgG following administration of MBP134^15,17^. However, direct discrimination between the endogenous antibody response and the exogenously administered mABs is difficult to achieve with affinity probes only. This was further complicated by the history of rVSV-ZEBOV vaccination of both patient and CP, also eliciting anti-GP antibodies ^21^. We therefore investigated whether mass spectrometry could directly quantify each of the two investigational mABs on the basis of specific peptide sequences derived from the variable regions of the immunoglobulins. For that, we expanded the spectral library by specific fragments from the protein sequences of the two monoclonal antibodies ^20^ (see **Methods**). Out of 74 precursors quantified for sequences matching the recombinant antibodies (after QC), we identified signals for 24 antibody peptide precursors that did not map to any human protein sequence as stored in the UniProt database. Of these, 13 peptide precursors were (1) exclusively detected in the patient and CP samples, but not in the control samples (**Extended Data Figure 1b**), or (2) had a much higher abundance in the patient and CP compared to the control samples (**Extended Data Figure 1c)**. All 13 of these precursors can be uniquely mapped to the amino acid sequences of one of the two mABs. Ten peptides were mapped to ADI-23774 and three peptides uniquely mapped to ADI-15878 (**Figure 2a, 2b**), enabling the quantification of both antibodies independently.

**Figure 2:**
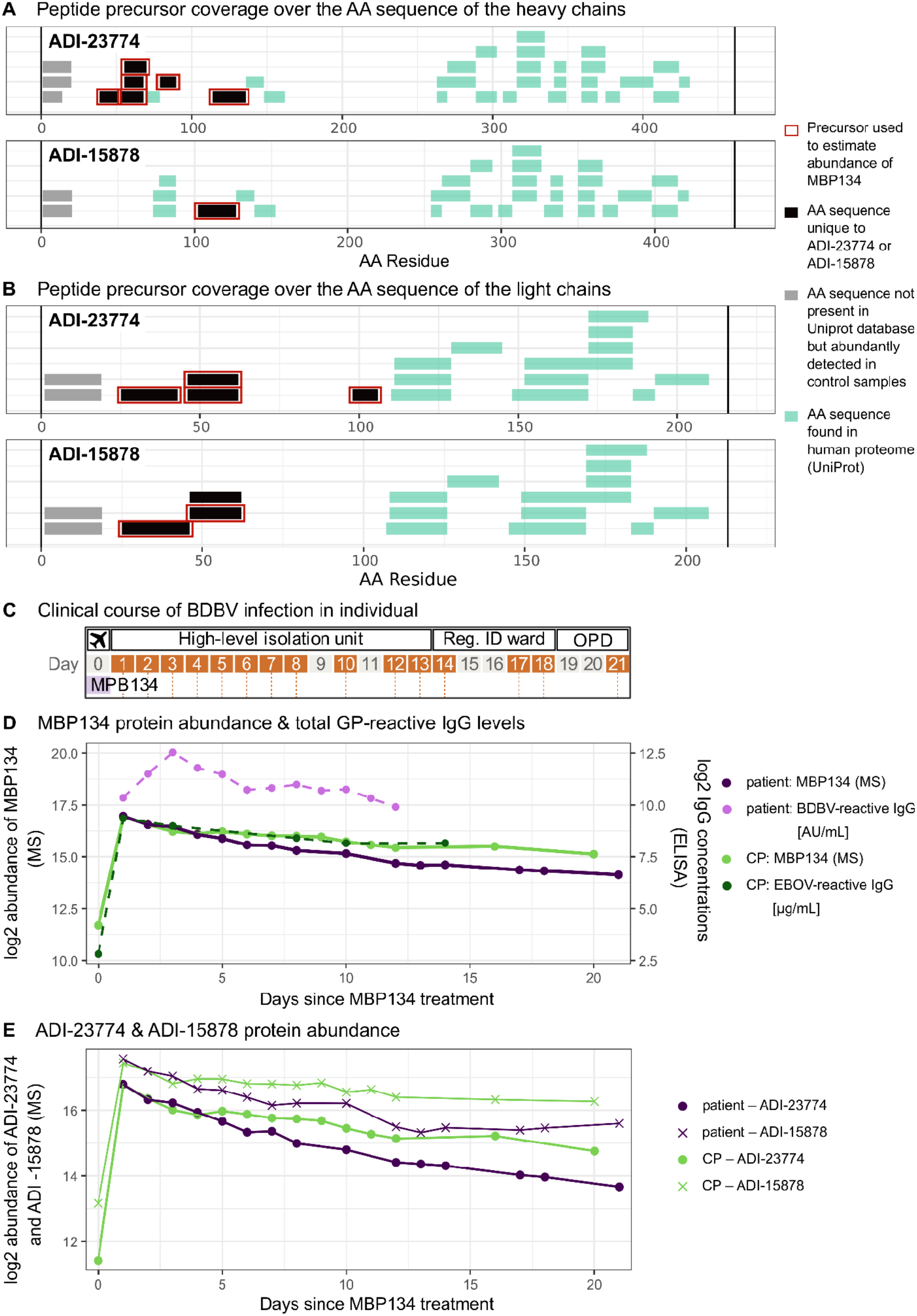
Sequence-specific quantification of two mABs contained in MBP134 from the whole blood proteome of the patient and contact person (CP). **a**) Wood’s plot of all peptide precursors detected in the patient & contact person in the heavy chains of ADI-23774 (top) and ADI-15878 (bottom). Precursors also present in the uniprot human proteome are light turquoise. Precursors that uniquely match the amino acid sequence of ADI-23774 and ADI-15878 are displayed in black, with a red square around them, if they were used for protein quantification. Sequences annotated as antibody specific, similarly abundant in healthy controls and patient/CP are grey. b) As a) but for the light chains of ADI-23774 and ADI-15878. c) Monoclonal AB treatment time course of the individual with BDBV infection. Days for which proteomic data has been generated are marked orange. d) Log2 abundance of the antibody proteins in patient (purple) and contact person (light green) over time (mABs were administered on day 0). Serology measurements of total GP-binding IgG are depicted in light purple dashed and green dashed lines. e) Log2 protein abundance of ADI-23774 and ADI-15878 estimated from the precursors uniquely mapping to each of the monoclonal antibodies.

In both the patient and CP, the peak mAB protein abundance, estimated from the 13 specific peptide precursors, was detected on day 1 following administration of MBP134 (**Figure 2d**, **Extended Data Figure 1d, 1e**). All specific precursors increased in the CP following administration of MBP134, and then revealed a pattern of decreasing intensity over 21 days of follow-up, upon which mAB levels had decreased by 86% of their maximum level in the patient, and 72% in the CP. On day 3, the last day of viral protein detection by proteomics, MBP134 signals had decreased by 30% of their peak level, and on day 8, the last day of PCR positivity, MBP134 signals had decreased by 69% of their peak level (**Figure 2d**). Interestingly, while this initial decline was similar in the two individuals, it was followed by a more pronounced decrease in the patient, resulting in consistently lower MBP134 abundance in the BDBV-infected patient compared to the CP (**Figure 2d**). Notably, while in the CP the BDBV-reactive IgG is explainable with the MBP134 abundance alone, in the patient the initial trajectory of the MBP134 abundance differed from that of the total BDBV-reactive IgGs, which showed an increase of BDBV-GP binding IgG until day 3, likely reflecting autologous antibody production in response to infection. Specific turnover rates of ADI-23774 and ADI-15878 were comparable between the patient and the CP (**Figure 2e**).

### Proteomics capture the systemic host response to BDBV infection over time

The profound longitudinal changes in the patient’s proteome, visualized in the PCA (**Figure 1c**), prompted us to characterize the proteomic response to BDBV infection. To identify proteins changing in the patient and CP over time, linear models were fitted separately to the proteomic data of both the patient and CP. In the patient, we detected a substantial response attributable to BDBV infection, in which over a quarter of quantified protein groups (414/1,467) changed significantly in abundance (adjusted p-value < 0.05), suggesting an extensive remodeling of the whole-blood proteome during BDBV disease and recovery over time (**Figure 3a, Extended Data Table 1**). In contrast, by the same criteria, we did not observe any proteins that significantly changed in the contact person, also not in response to the administration of the high dose of neutralizing antibodies (**Figure 3b**). This absence of any significant proteomic changes would be consistent with a favorable safety profile of MBP134 when used as a preventive treatment or post-exposure prophylaxis^17^.

**Figure 3:**
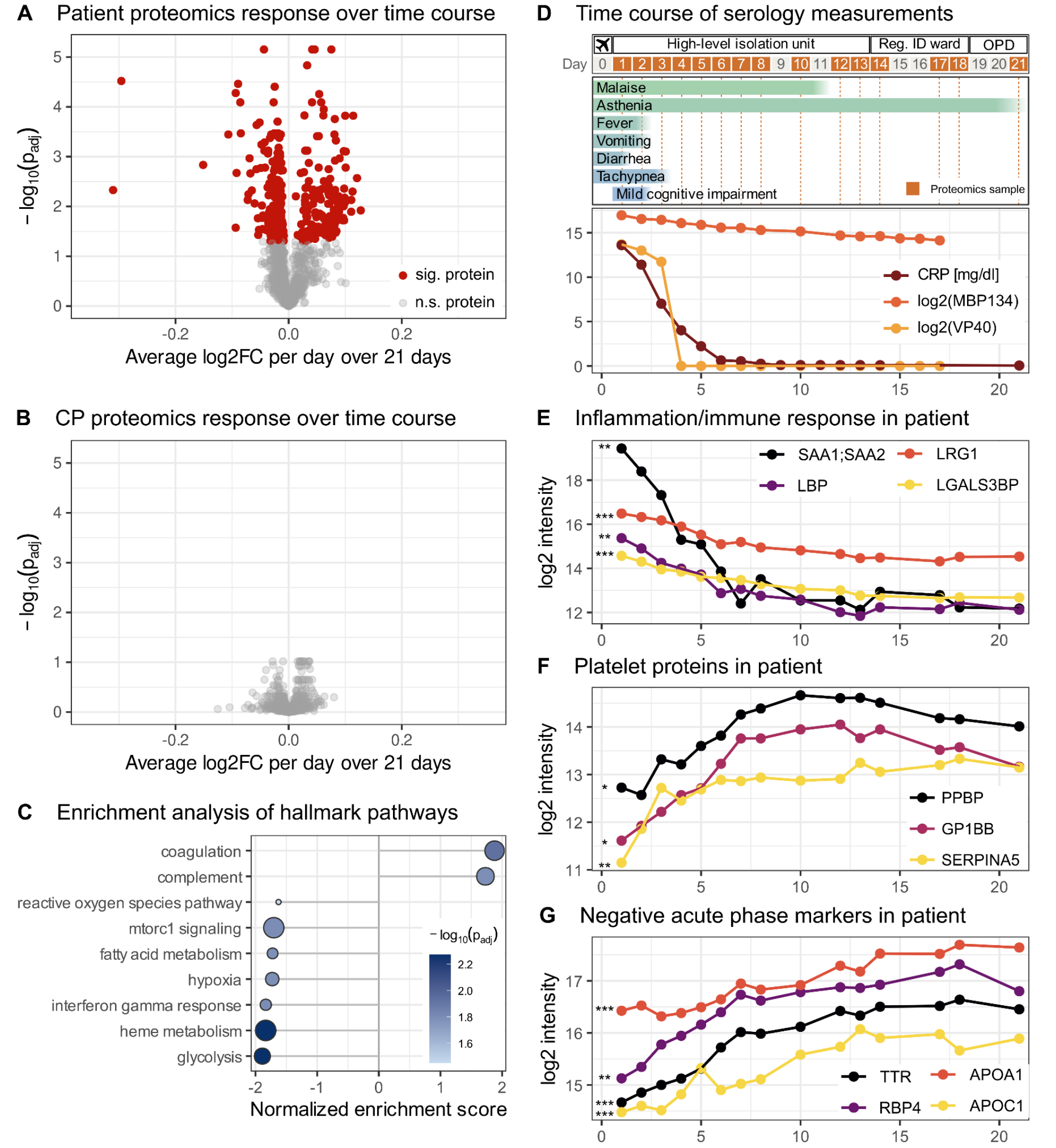
Proteomic host response to BDVB infection over time. **a)** Proteomic changes in patient versus controls (expressed as Volcano plot of the estimate from the linear model modelling protein abundance against sample day in the patient). Significantly changed protein levels (adj. P-value < 0.05) are highlighted in red. **b)** Same as a), showing the proteome of the CP. **c)** All significantly enriched hallmark pathways^22^ changing over the course of time in the patient. A positive normalized enrichment score (NES) corresponds to an increase in the abundance of these proteins over time, while a negative NES corresponds to a decrease in the abundance of the proteins. Adjusted p-value is indicated by color and set size is indicated by size. **d)** Diagnostic parameters; viral protein abundance, MBP134 abundance, CRP ml/dL. **e)** Time course of inflammation & immune response proteins in the patient over sample day. **f)** Time course of platelet proteins & SERPINA5 in the patient over sample day. **g)** Time course of negative acute phase response proteins in the patient over sample day. FDR adjusted p-values as estimated from the linear models are shown in panels 2e-f (* <0.05, ** <0.01, *** <0.001, n.s. = non significant).

Pathway enrichment analysis revealed coordinated changes in the BDBV patient across several biological processes along the disease and recovery course, characteristic of systemic viral infection. Of 36 hallmark pathways ^22^, ten were significantly enriched, including coagulation, complement, and interferon-gamma response (**Figure 3c**). Generally, coagulation– and complement-associated protein levels increased during the recovery phase, whereas the interferon-gamma response pathway decreased, consistent with the resolution of the pronounced immune and hemostatic perturbations characteristic of acute ebolavirus disease ^23,24^.

Tracking disease progression (**Figure 3d**), serum amyloids A1 and A2 most clearly captured the magnitude and rapid alleviation of the acute phase response. At admission, the abundance of SAA1;SAA2 was more than 2^6^-fold higher in the patient than in the CP, but decreased rapidly during the first week and eventually dropped to the levels measured in the CP (**Extended Data Figure 2a**). Abundance decreases were also observed for other inflammation and immune response markers including LBP, LRG1 and LGALS3BP (**Figure 3e**). Similarly, the coagulation and endothelial proteins such as fibrinogens, VWF and VCAM1 decreased over time (**Extended Data Figure 2b**), while platelet markers (e.g. PPBP, GP1BB) and SERPINA5 increased (**Figure 3f**), reflecting resolution of deranged coagulation, vascular injury, and recovery of platelet counts. Negative acute-phase and transport proteins such as transthyretin (TTR), retinol-binding protein 4 (RBP4) and apolipoproteins APOA1, APOC1, which are typically suppressed during acute inflammation ^25^, increased over the course of recovery (**Figure 3g**), mirroring the decline of the positive acute-phase markers.

Taken together, these changes reflect a coordinated transition from acute systemic inflammation and vascular injury towards restoration of homeostasis, with the acute phase generally resolving during the first week after treatment initiation in the patient. The CP showed no proteomic indication of BDBV disease and no significant host response to the application of MBP134.

## Discussion

Emerging infectious diseases (EIDs) pose a significant challenge for diagnostics and monitoring, as dedicated assays, and in particular pathogen-specific tools, may not be readily available. In the case of high-consequence infections such as Ebola virus disease, extensive safety precautions and biosafety regulations add additional layers of complexity for diagnostics and host response monitoring. Here, we demonstrate the utility of mass-spectrometry based proteomics as a complementary approach to fill gaps of established diagnostic procedures, without the need for analyte-specific affinity reagents, and when procedures need to be set up rapidly. BDBV had only caused a limited number of human infections before the current outbreak and BDBV specific reagents have not been broadly available. The principle of capturing host response and disease severity by proteomics was demonstrated early in the COVID-19 pandemic, when untargeted, data independent acquisition (DIA-MS) plasma proteomics could rapidly characterize unknown host-response signatures, stratified severity, and predicted outcome ^8,10,26^, and was later also applied to other EIDs such as mpox ^9,11^. Notably, proteomics can increasingly be operated on the basis of low sample volumes. For example, our standard workflow starts from 40µl or serum or plasma, but it can produce sufficient material for proteome analysis starting from as little as 1µl of plasma ^8^. In endemic settings, but also in situations that require high-level biocontainment, even the generation of plasma or serum samples can be challenging. Therefore, we herein extended the concept by exploring the potential of whole-blood samples as input material, and performed our analysis on 100ng of peptides, prepared from 20 µL of inactivated whole-blood extracts. We achieved a high level of sensitivity, so that from the same samples we were able to simultaneously quantify (1) proteins derived from the viral pathogen, (2) both administered monoclonal antibodies independently, distinguishing them from one another and from endogenous immunoglobulins, and (3) the systemic host response.

An important advantage of mass spectrometry-based proteomics is its ability to directly detect and quantify viral proteins without amplification or affinity reagents. Although direct measurement can impose limits on sensitivity, the direct quantification overcomes amplification biases and nonspecific affinity interactions inherent to the indirect methodologies. Previous studies detected ebolavirus proteins, including GP, VP40, and NP, by mass spectrometry in depleted plasma ^24^. Here, using latest-generation LC-MS technology, we directly detected and quantified the BDBV structural matrix protein VP40 out of whole blood, without requiring sample depletion or protein enrichment. On the technical end, this demonstrates the sensitivity of modern proteomics for rapidly investigating emerging pathogens when dedicated diagnostic assays are unavailable, and without the need to prepare plasma, serum, and depleted derivatives thereof. Furthermore, VP40-derived peptides can distinguish between EBOV, SUDV, and BDBV ^27^, providing species-specific molecular evidence of infection. On the biological end, the direct protein detection matters, because attempts to isolate replication-competent virus from the patient were unsuccessful. Our data provided direct evidence of BDBV protein presence, at least during the first three days following MBP134 administration. Notably, VP40 levels declined below the detection limit by day 4, whereas viral RNA remained detectable by RT-PCR in plasma until day 9. This difference may reflect the lower sensitivity of direct protein detection, but could also result from the persistence of viral RNA after circulating viral protein levels have already declined. Remarkably, the disappearance of detectable VP40 closely coincided with clinical improvement, highlighting the complementary information that direct viral protein measurements can provide over indirect diagnostic tools for monitoring infection and recovery.

From the same measurement, we were also able to perform sequence-specific quantification of both recombinant antibodies of the investigational MBP134 therapy. While conventional GP-binding serology cannot readily distinguish between administered monoclonal and endogenous GP-reactive IgG, MS enables MBP134-specific sequence identification, including peptides unique to each of the two mABs, respectively. We demonstrate that specific mAB detection was possible even in the highly complex sample of whole blood containing both endogenous and exogenous immunoglobulins, without requiring enrichment, recombinant antigens, or anti-idiotype antibodies^28,29^. MBP134 was quantified in patient and CP blood throughout the 21-day follow-up, at the end of which it had decreased by 72% and 86% of its maximal concentration. Both antibodies declined more rapidly in the patient than in the contact person. Furthermore, while the decline of MBP134 started instantly in the patient, the total anti-BDBV GP IgG levels increased until day 3. Detecting this difference indicates an endogenous humoral immune response in the patient during the initial phase of infection. Contrarily, in the contact person, no differences between the measurements were observed, as the decline of both MBP134 and total anti-EBOV GP-IgG started directly after mAB administration. Our data allowed us to distinguish both monoclonal antibodies and to quantify them simultaneously. Overall, we detected similar concentration trajectories of both mABs in both the time course of patient and CP. These results thus provide a case support about similar turnover rate of the monoclonal antibodies in the therapy ^30^. At the same time, the trajectories of both mABs are not identical. The detected differences appear minor and manifest mostly at later timepoints, after viral clearance, and are thus unlikely of biological relevance in the case studied herein. The results suggest however, that our methodology could be able to capture differences of *in vivo* turnover rates of simultaneously applied mABs from small volumes of whole-blood samples. This method may therefore be applicable for immunotherapy monitoring in general.

In parallel to pathogen and mAB detection, whole-blood proteomics was able to capture the in-depth systemic host response to BDBV infection. In the patient, more than a quarter of all detected proteins changed significantly during recovery, whereas no comparable longitudinal changes were observed in the clinically unaffected CP. In line with previously recorded host response signatures in Ebola virus disease ^24,31^, the most pronounced alterations observed in the patient were enriched for proteins of the acute phase response, accompanied by alterations to immune response, as well as coagulation and endothelium associated proteins. By using whole-blood as a matrix, we were furthermore able to capture cellular markers including platelet proteins. Our longitudinal dataset allowed us to record the temporal progression of these changes, and correlate them with the clinical course. SAA1;SAA2 showed the greatest initial dysregulation, but rapidly approached levels in the CP, coinciding with the rapid resolution of acute symptoms such as fever and vomiting, whereas LBP, LRG1, negative acute phase and coagulation proteins showed a more gradual response and resolution. These distinct temporal patterns are consistent with the rapid resolution of inflammatory signatures alongside a slower restoration of platelet-, coagulation-, and lipoprotein-associated proteins during recovery ^24^.

In summary, we establish a framework for integrated molecular monitoring of an EID with an unprecedented investigational therapeutic intervention. MS-based proteomics enabled longitudinal assessment of viral protein abundance and host responses, while independently tracking the kinetics of the investigational monoclonal antibodies within a mixed endogenous and exogenous humoral immune response. The use of low volumes of whole blood simplifies sample collection and processing, and may facilitate deployment in resource-limited outbreak settings, potentially including dried blood sampling. This approach could complement affinity-based diagnostics during EID outbreaks.

## Methods

### Patients and biosamples

The patient, the CP, and 8 age and sex-matched healthy controls (HC) were enrolled in the Markers for the Early Detection of Infections (MEDICS) study, a prospective, longitudinal cohort study conducted at Charité – Universitätsmedizin Berlin (German Clinical Trials Register identifier: DRKS00034622), aiming to improve the diagnostics, risk stratification, and prognosis of infectious diseases through the longitudinal analysis of clinical, molecular, and immunological parameters. The study protocol was reviewed and approved by the Ethics Committee of Charité – Universitätsmedizin Berlin (EA4/255/23).

### Serology

Serum samples were generated and inactivated as described previously ^15,17^. Serum IgG reactivity against BDBV GP (patient) or EBOV GP (CP) was determined by ELISA ^17,32^. In brief, plates were coated with recombinant GP (3 µg/ml) overnight at 4 °C, blocked with 5% BSA/0.1% Tween 20 in PBS, and incubated with serially diluted samples starting at 1:20; bound IgG was detected using HRP-conjugated anti-human IgG and ABTS substrate, with absorbance measured at 415 and 695 nm. To quantify BDBV-reactive IgG levels in the patient, standard curves using vaccine plasma spiked with 1 µg/mL MBP134 (defined as giving a signal equivalent of 1 arbitrary unit (AU) per milliliter) were used. To quantify EBOV-reactive MBP134 concentrations in the CP while accounting for pre-existing EBOV reactivity at baseline (likely mediated by earlier vaccination), CP-specific standard curves were generated by spiking the baseline sample with 100 µg/ml MBP134 and defining the signal obtained by the spiked sample as equivalent of 100 µg/ml MBP134.

### Sample preparation for whole blood proteomics

For each sample, 75µl of whole blood was mixed with 25µl of 10% SDS, 20mM DTT and incubated at 95°C for 10 mins. All samples were submerged in boiling water (100°C) for 15 mins and stored at –20°C. Prior to processing, samples were thawed and one volume of lysis buffer (10% SDS, 100 mM DTT, 100 mM Tris-HCl, pH 8) was added and samples were heated at 80 °C for 5 min and mixed by pipetting to re-liquefy. Following centrifugation at 20,000 × g for 10 min, 20 µL supernatant was transferred to a 96-well TwinTec plate (Eppendorf). Denaturation/alkylation buffer (150 mM Tris, pH 8, 200 mM CAA, 5% SDS; 30 µL) was added, followed by incubation at 80 °C for 5 min and cooling to room temperature. Samples were processed by suspension trapping ^33^. Briefly, 6 µL 12% phosphoric acid was added, and samples were mixed with 400 µL binding/wash buffer (100 mM Tris-HCl, pH 8.0, 90% methanol). The mixture was loaded onto a 96-well glass-fibre plate (Omega Bio-tek) mounted on a receiver plate (Waters), centrifuged at 500 × g for 1 min, and washed four times. Proteins were digested overnight with trypsin. Peptides were eluted, transferred to an MCX plate (Waters), and purified according to manufacturer’s protocol.

### Liquid chromatography–mass spectrometry

#### LC-MS/MS Analysis

Approximately 100 ng of peptides were analyzed on an Orbitrap Astral Zoom coupled to a Vanquish Neo UHPLC system (Thermo Fisher Scientific). Peptides were separated on a 5.5 cm µPAC column in trap-and-elute mode using a 14 min gradient at 1.25 µL/min. Data was acquired in nDIA mode over m/z 380–980 at 240,000 resolutions, using 2 Th DIA windows covering m/z 150– 2000.

### Proteome quantification and data processing

#### Library Generation and DIA data preprocessing

Raw mass spectrometry files were processed with DIA-NN (*v2.3.1*)^18^. The spectral library was predicted in DIA-NN (*v2.3.1*) combining the fasta files of the amino acid sequences of the human proteome (UniProt UP0000055640, accessed on the 08th September 2026)^19^, and the bundibugyo virus sequences (pathoplexus.org, accession number PP_006XXY5.1). The protein sequences of the therapeutic antibody were obtained from the patent (US12209117B2)^20^. The DIA-NN search was run with default parameters except of: MS1 accuracy 4, MS2 accuracy 10, and match between runs (MBR) was applied in a second pass. All other computational analyses were run under R 4.6.1 on Ubuntu 24.04.3 LTS.

#### Sample preprocessing and quantification of protein abundances

*‘Precursor.Normalized’* precursor intensities were log2 transformed. Samples with over 40% missingness on precursor level were removed from all further analysis, resulting in one removed patient sample. Therefore, 15 samples of the patient (days after MBP134 treatment: 1, 2, 3, 4, 5, 6, 7, 8, 10, 12, 13, 14, 17, 18, 21), 15 samples of the contact person (days after MBP134 treatment: 0, 1, 2, 3, 4, 5, 6, 7, 8, 9, 10, 11, 12, 14, 20), and 16 healthy control samples were included in further analyses. Precursors not present in at least 50% of all samples or 80% of the patient samples were excluded from the analysis (17,230 precursors from 2,101 protein groups remaining). Data was median centered sample-wise based on the 8,436 precursors detected across all samples. Subsequently, protein abundance was estimated with maxFLQ^34^ (R package iq *v2.0.1*)^35^ for all protein groups with at least 2 detected precursors (n = 1,467 protein groups). PCA was estimated using 1242 protein groups detected in all samples (R package FactoMineR *v2.16*)^36^.

#### Detection and quantification of bundibugyo viral proteins by full blood proteomics

Precursors mapping to the matrix protein VP40 of the bundibugyo virus were detected. We used the first pass DIA-NN data (before MBR), median centered the data based on precursors detected across all samples (6,867 precursors in first pass) and estimated the abundance of VP40 with maxLFQ.

#### Detection and quantification of MBP134 by untargeted proteomics

Precursors mapping the MBP134 were mapped to all samples as the spectral library included precursors specific to these therapeutic antibodies given to the patient and the contact person. A precursor matrix was retrieved including all precursors mapping to MBP134 over all samples. Precursors, that were also annotated to the human proteome in UniProt, were removed from any MBP134 specific analysis, as they could not be specific for MBP134. The NA pattern from the first pass in DIA-NN (before MBR) was transferred to the second pass data (after MBR) to remove any precursors detected only during the second pass as these have a higher likelihood of being false positives resulting from MBR. To quantify the protein abundance of MBP134 maxFLQ was applied, using precursors that were (a) only present in samples from the patient and contact person and (b) precursors that were at least double as abundant in the patient and contact person compared to the healthy control samples (**Data Figure 2a, 2b**). Precursors that were as abundant in the healthy control samples as they were in the patient and contact person (difference in log2 < 2) were not taken into further consideration. For estimating protein abundance of the two different mABs, maxLFQ was applied to the precursors unique to only one of the mAB sequences, resulting in individual protein abundances for ADI-22774 and ADI-15878.

#### Host Proteome analysis

Linear models (R package stats, R version *4.6.1*) were fitted per protein (*Protein_i_*) across the patient samples with the sample day as the covariate:

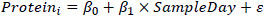

P-values were estimated using t statistics and adjusted for false discovery rate using the Benjamini-Hochberg procedure (R package stats). The same approach was applied to the data of the contact person excluding the first sample day (as the contact person was given the antibody after the first sample day). Proteins with an adjusted p-value below 0.05 were defined as significant.

#### Pathway enrichment analysis

Pathway enrichment analysis was performed via fast gene set enrichment analysis (R package fgsea *v1.38.0*)^37^. Proteins were ranked by the t-statistic derived from the linear model testing abundance change over time in the patient. Enrichment analyses were performed on a hallmark gene set collection^22^. Protein groups containing multiple UniProt IDs mapping to different genes were excluded prior to analysis. Gene sets with fewer than 10 members were excluded. Pathways with an adjusted p-value (Benjamini-Hochberg) below 0.05 were considered significantly enriched.

## Data and code availability

Data and code are available upon reviewer request.

## Data Availability

All data produced in the present study are available upon reasonable request to the authors.

## Acknowledgements

We thank the patient, contact person and healthy participants for granting informed consent for analysis of their biosamples and publication of their data. We thank Mapp Biopharmaceutical for providing MBP134 under an eIND authorization. We also thank STAKOB (Ständiger Arbeitskreis der Kompetenz und Behandlungszentren für Krankheiten durch hochpathogene Erreger) for coordinating the German HLIU network and for consultation and organizational support in the management of this case. We acknowledge our colleagues from Robert Koch Institute for help in virological analyses and sample inactivation. We would like to express our sincere gratitude to our colleagues from the Bureau of Medical Services at the US Department of State and the Phoenix Air Group for their critical contribution to the successful medical evacuation of the patient and his family. We thank the Berlin University Alliance (BUA) for supporting the BUA core facility with grant 515_BUA_Proteomics that supported the acquisition of the Astral Zoom mass spectrometer and its maintenance. L.E.S. and F. Kl. acknowledge funding from the Federal Ministry of Research, Technology and Space (BMFTR) through COVIM, the Collaborative Immunity Platform of the Network of University Medicine (NUM; FKZ: 01KX2626).

## Author contributions

P.T.-L, L.B., J.S. and F.Ku. processed patient samples in the HLIU. P.T.-L, A.U., F.P., M.S., T.L., K.M.H., H.N.L., C.G., L.E.S., and F. Ku provided and supervised clinical care of the patient and the contact person and contributed to acquisition of the data. S.J. supported sample processing and logistics. A.F. provided support by sample inactivation. T.D.B, V.C. and C.D. performed virological analyses. P.T., M.Z., H.G. and F. Kl. designed, performed and analyzed the serological assays and analyzed the data. T.S. and D.L. performed sample preparation for proteomics. K.T.-T. performed LC-MS/MS experiments. M.M. supported and supervised LC-MS/MS sample preparation and measurements. L.N. designed and performed MS data processing, protein quantification and data analysis. L.N., P.T.-L., F.Ku. and M.R. interpreted results. L.N., P.T.-L., F. Ku. and M.R. wrote the manuscript. F.Ku. and M.R. coordinated and supervised the work.

All authors provided critical review and contributed to the revision of the manuscript.

## Charité Ebola Taskforce

Joram Arzig, Clara Bergmann, Andreas Binke, Tobias Bleicker, Markus Brack, Felix Bremer, Katharina Breuer, Sophia Brumhard, Carolin Burschberg, Martin Büttner, Nilgün Cetrefli, Anika Cleemann, Thomas Cronen, Jan Doehn, Daniel Dyba, Martin Eicher, Jana Faller, Paul Feldmann, Susanne Fieberg, Frieder Gabriel, Dominik Geus, Louise Götze, Julia Gradwohl, Chris Grätz, Matthias Gröschel, Tamara Hartmann, Kim Heimsch, Wolfgang Hinkeldey, Julius Hoffmann, Johanna Hopp, Johanna Horn, Mareen Höwler, Silvija Ilic, Jennifer Janssen, Terence C. Jones, Jannina Kadereit, Jonas Kerbaum, Katharina Klement, Thomas Klotzkowski, Christoph Knoch, Sören Kolbe, Anett Kolizius, Helene Kriedemann, Tassilo Kruis, Fiona Lawrenz, Julia Lichtblau, Rebecca Lorenz, Felix Machleidt, Tiina Mauno, Shima Mecklenbräuker, Julia Melchert, Nikolai Menner, Gina Maria Michalsky, Marcel A. Müller, Miriam Müller, Holger Müller-Redetzky, Joanna Muszynska, Viola Marie Nagata, Nino Neumann, Anne Österby, Michela Perotti, Lennart Pfannkuch, Moritz Pfeiffer, Ursula Pfitzner, Brar Piening, Peter Radünzel, Sibylle Reinsch, Katharina Richter, Julia Riedmann, Stephanie Rohrbach, Laura Rose, Violeta Sanchez Alvarez, Bricel Selene Santiago Quintana, Sylvia Schaber, Renate Schaffernicht, Viktoria Schenkel, Melanie Schmele, Marie L. Schmidt, Birgit Schnödewind, Maike Schröder, Saskia Schulz, Josua Sellmaier, Rincy Simon,André Solarek, Benjamin Stadtmann, Clara Steinacker, Ansgar Stenzel, Nicole Stobäus, Yasmin Stoppe, Montana Louis Tatum, Talitha Veith, Tobias Wagelöhner, Ulrich Wagner, Michael Weber, Nadine Weeverink, Friedrich Welz, Dana Wolff, Ellen Wrzolek, Nikolai W. Zaki, Desiree Zeegers-Bachmann & Thomas Zoller

The members of the Charité Ebola Task Force coordinated and participated in patient care, sample acquisition, and data generation.

## Extended Data Figures

**Extended Data Figure 1:**
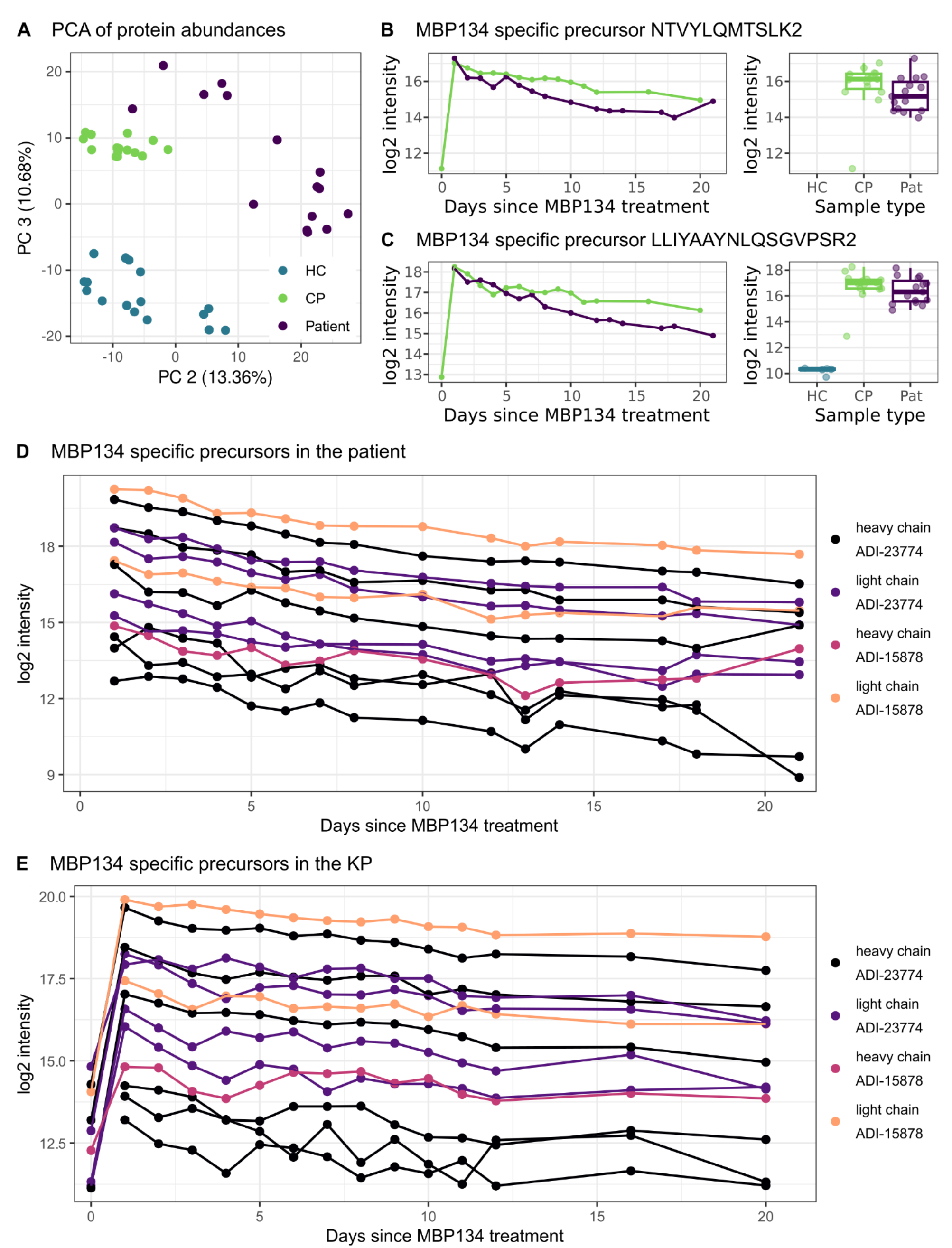
**a**) PCA of patient (purple), contact person (green) & healthy control samples (blue). **b)** Log2 intensity of example precursor NTVYLQMTSLK2 of one of the given antibodies in the patient (purple) and contact person (green) over time. Top right: Log2 intensity of NTVYLQMTSLK2 across all samples (not detected in healthy control). Colors as in a). **c)** Left: Log2 intensity of example candidate precursor LLIYAAYNLQSGVPSR2 of one of the given antibodies in the patient and contact person over time. Right: Log2 intensity of LLIYAAYNLQSGVPSR2 across all samples. Colors as in a). **d)** MPB134 specific precursors mapped over the days after MBP134 treatment in the patient. Precursors are colored based on if they are from the light or heavy chain, and from which of the two different mAB they originate. **e)** As d) but for the contact person.

**Extended Data Figure 2:**
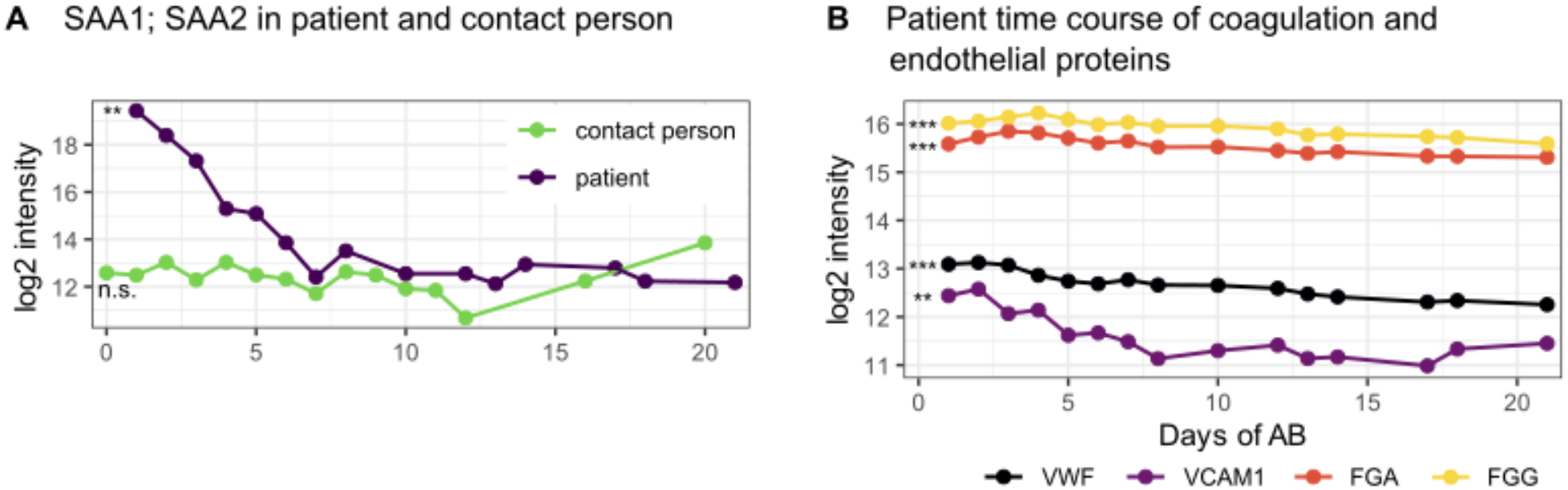
Proteomic host response over time. **a**) Time course of inflammation responding protein SAA1 & SAA2 in the patient (purple) and contact person (green) over time. Adjusted p-values estimated from the linear models are shown (* <0.05, ** <0.01, *** <0.001, n.s. = non significant). **b)** Time course of coagulation & endothelial proteins in the patient over sample day.

